# Integrated fluid management in paediatric dengue care and reduced progression to shock and fluid overload: a 20-year longitudinal study in Nicaragua

**DOI:** 10.64898/2026.12.01.26369316

**Authors:** Federico Narvaez, Jaime A. Cardona-Ospina, Miguel Plazaola, Gerald Vasquez-Aleman, Carlos Montenegro, Sergio Ojeda, José Victor Zambrana, Elsa Videa, Kattiela Sandino, Karina Gaitan, José G. Juarez, Guillermina Kuan, Eva Harris, Angel Balmaseda

## Abstract

**Background:** Randomised trials and observational studies of intravenous fluid therapy for dengue have established its role in treating severe disease and reducing recurrent shock. However, evidence that fluid management can prevent progression to severe outcomes among children without severe disease at admission remains limited.

**Methods:** We performed a longitudinal observational analysis of prospectively collected data from hospitalised children aged 6 months to 17 years with laboratory-confirmed dengue between November, 2004, and January, 2025. We compared four clinical management periods (2004–08, 2009–15, 2016–20, and 2021 onwards) reflecting changes in triage, clinical monitoring, and intravenous fluid therapy in Nicaragua. The primary outcome was incident shock after hospital admission. We used adjusted discrete time hazards models to estimate progression to severe dengue disease outcomes. We applied an interventional decomposition analysis using g-computation to estimate the reduction in shock risk attributable to changes in the intravenous fluid volume strategy. Fluid overload was assessed among children who received intravenous fluid therapy.

**Findings:** Among children without shock on hospital admission, incident shock decreased from 8·1% in 2004–08 to 1·1% from 2021 onwards (adjusted hazard ratio 0·06, 95% CI 0·02–0·21). Intravenous fluid therapy was initiated progressively earlier across management periods. Fluid overload decreased from 26·7% to 2·1% (adjusted hazard ratio 0·12, 95% CI 0·05–0·29). G-computation estimated a 6·72 percentage-point reduction in shock risk (95%CI 0·90–15·28), of which 2·64 percentage points (95% CI 1·17– 4·86), was attributable to the previous-day fluid therapy process.

**Interpretation:** Clinical management periods characterised by earlier triage, structured monitoring, and revised crystalloid-fluid management were associated with lower progression to shock and less fluid overload. The interventional decomposition showed that the intravenous fluid volume strategy contributed to prevent progression to shock. These findings support implementation of dengue management as an integrated system of triage, monitoring, and dynamic fluid adjustment.

**Funding:** US National Institutes of Health.

**Research in context:** *Evidence before this study:* We searched PubMed from database inception to July 10, 2026, using the terms “dengue” AND “fluid” AND “therapy”, without language restrictions. We included randomised controlled trials (RCTs) and observational studies evaluating intravenous (IV) fluid management in patients with dengue, and excluded case reports, reviews, and study protocols. Of 280 records identified, 23 articles underwent full-text assessment: seven RCTs, ten retrospective observational studies, four prospective observational studies, one cross-sectional study, and one secondary analysis of prospectively collected trial data. None of the included studies assessed IV fluid therapy to prevent progression to severe dengue disease in children. RCTs predominantly enrolled children with established dengue shock syndrome and compared crystalloid, colloid, or alternative resuscitation fluids using outcomes such as recurrent shock and rescue-fluid requirements. Evidence concerning fluid therapy before overt shock was limited to retrospective studies in adults without conclusive results. Meta-analysis was not appropriate because of substantial heterogeneity in populations, disease stage, fluid exposures, study designs, and clinical outcomes.

*Added value of this study:* Using 20 years of prospective, patient-level data from 2,094 hospitalised children with laboratory-confirmed dengue, this study extends the evidence on fluid therapy beyond the resuscitation of established dengue shock syndrome to prevention of clinical deterioration upon admission. We found that earlier, crystalloid-based fluid therapy was associated with a lower risk of progression to shock and severe dengue disease among children who did not have severe disease at admission. Our intervention decomposition analysis revealed that part of the reduction in shock risk is attributable to changes in fluid volume management, but that the benefit of fluid therapy depended also on the broader clinical context in which fluid management decisions were made. Our findings provide real-world evidence that timely crystalloid fluid administration and repeated adjustment or de-escalation can help prevent progression to severe dengue disease while limiting fluid overload.

*Implications of all the available evidence:* The available evidence, together with this 20-year longitudinal analysis, indicates that a crystalloid-based fluid strategy can reduce progression to severe dengue disease among hospitalised children who do not have severe disease at admission. However, changes in fluid volume management practices account for a part of the risk reduction, underscoring the importance of the full context of clinical care in which fluid management decisions are made. Early recognition of deterioration, structured monitoring, timely initiation of crystalloid therapy, and repeated adjustment and de-escalation of fluid volumes appear necessary to prevent progression while limiting fluid overload. Dengue guidelines should therefore be implemented as integrated systems of triage, observation, monitoring, and dynamic fluid management rather than as fixed fluid-volume algorithms alone. Further studies should assess the implementation and external validity of these interventions in other endemic settings.

## Introduction

Dengue is an expanding global health threat and the most prevalent arboviral disease worldwide, caused by four antigenically distinct dengue virus serotypes (DENV1–4).^1^ There are an estimated 50 million dengue cases annually globally, with nearly 4 million requiring hospitalisation each year.^2^ Although most symptomatic infections are self-limited, a subset of patients progress to severe disease characterised by plasma leakage, shock, and haemorrhagic manifestations.^1^ In the absence of a specific antiviral therapy, current management relies on early diagnosis, close monitoring, timely recognition of clinical deterioration, and high-quality supportive care.^3–6^

Fluid management is the cornerstone of supportive care for dengue. Randomised controlled trials (RCTs) and retrospective observational studies have established the role of intravenous (IV) fluid therapy on haemodynamic recovery and reduction of recurrent shock, as well as their potential risks, including respiratory compromise, mechanical ventilation, and cost.^7–11^ Despite the established role of fluid resuscitation in severe disease, evidence regarding the real-world effects of guideline-driven changes in preventing disease progression remains limited. Specifically, little is known about how changes in the fluid management strategy, combined with early detection, structured triage, and close monitoring, impact progression to shock or severe disease while limiting risk of fluid overload. This gap is especially relevant because dengue care is usually delivered under epidemic pressure and often in resource-constrained hospitals where decisions about admission, observation, reassessment, and fluid adjustments must be made repeatedly and at scale.

Nicaragua provides a rare opportunity to examine this question. Since 2004, the Pediatric Dengue Cohort Study (PDCS) and Pediatric Dengue Hospital-based Study (PDHS) have maintained prospective clinical surveillance, laboratory confirmation, and detailed longitudinal hospital data among children with dengue.^12–14^ Over the same period, paediatric dengue management evolved through sequential phases: use of the WHO 1997 classification, adoption of the WHO 2009 severity framework, implementation of structured fever-care and monitoring systems, and subsequent refinement toward more conservative fluid management. Leveraging this platform, we treated these sequential changes as a 20-year natural experiment to evaluate whether evolving dengue care was associated with reductions in progression to severe outcomes and fluid overload and to estimate the extent to which changes in IV fluid therapy contributed to reduced progression to shock in real-world practice.

## Methods

### Study design and participants

We conducted an observational longitudinal analysis within the PDCS^13^ and PDHS in Nicaragua^12,14^. We included children from 6 months to 17 years of age with laboratory-confirmed dengue who received inpatient care at the Hospital Infantil Manuel de Jesús Rivera (HIMJR), the national paediatric reference hospital, and received IV fluid therapy between November 23, 2004, to January 31, 2025. The primary objective was to evaluate the association of sequential changes in dengue case management on severe dengue disease outcomes among hospitalised children. Secondary objectives were to characterise changes in IV fluid use, examine the risk of fluid overload, and estimate the extent to which changes in outcomes were explained by changes in IV fluid volume administration.

### Setting

The PDCS is an ongoing prospective cohort established in 2004 at the Sócrates Flores Vivas Health Center, a primary care facility in District II of Managua^13,15^. The PDHS was initiated in 2005 and is based at the HIMJR in Managua.^12,14^ Detailed descriptions of both study settings are provided in the Supplementary Methods. Children presenting with fever, or rash without fever (since July 2016), were systematically screened for dengue, Zika, and chikungunya.^16^ Suspected cases underwent molecular, virological, and serological confirmation using paired acute and convalescent samples, as detailed in the Supplementary Methods.

### Data sources

Clinical information, including more than 150 variables, and fluid intake/output were collected every 12 hours during hospitalization. After systematic monitoring by a clinical supervisor, data were digitised by double-data entry, with quality-control checks performed daily and weekly. A standardised questionnaire was used to record demographic and epidemiological characteristics. Data were captured using a harmonised electronic platform developed in PostgreSQL version 12. Clinical, laboratory, and fluid therapy data were harmonised into a patient-day dataset before analysis.

### Procedures

We compared four sequential dengue management periods defined by national policy changes, WHO guideline transitions, and local protocol adaptations implemented within the PDCS and PDHS. These periods reflected progressive changes in how children with suspected or confirmed dengue were triaged, monitored, treated with IV fluids, and reassessed for complications. The management periods were defined *a priori* as 2004–2008, 2009–2015, 2016–2020, and 2021 onwards (Supplementary Methods). Detailed fluid dosing algorithms by period are shown in Supplementary Figure 1, and the main operational components of each period are summarised in Supplementary Table 1. Across all periods, children were assessed using standardised clinical forms and laboratory testing. Clinical management included repeated assessment of vital signs, haemodynamic status, warning signs, fluid intake and output, complete blood cell count (including haematocrit and platelet count), and evidence of plasma leakage. The intensity of monitoring, threshold for IV fluid initiation, and approach to fluid volume adjustments varied by period according to guideline updates and local protocols (Supplementary Figure 1).

For replication and guideline interpretation, we conceptualised the clinical management periods as changes in nine operational domains: classification framework, initial triage focus, site of initial observation, threshold for IV fluid initiation, intensity of fluid management, IV fluid escalation and de-escalation strategy, monitoring, and safety surveillance for fluid overload. The primary comparison was not intended to isolate a single protocol element, but to evaluate the real-world effect of sequential implementation and refinement of an integrated dengue care strategy (Supplementary Table 1).

### Outcomes

Because this analysis compared severe dengue disease outcomes across more than two decades, the primary clinical outcome was shock, which was defined consistently throughout the observation period.^14,17^ Shock was defined as capillary refill longer than two seconds in the presence of tachycardia, tachypnea, weak pulse or cold extremities (compensated shock) or hypotension for age or pulse pressure ≤20 mmHg accompanied by at least one sign of circulatory compromise, including weak or undetectable pulse, tachycardia, cold extremities, or capillary refill longer than 2 seconds (hypotensive shock).

Secondary outcomes were severe dengue (SD) according to the WHO 2009 classification^3^ and dengue haemorrhagic fever/dengue shock syndrome (DHF/DSS) according to the WHO 1997 classification (Supplementary Methods).^6^ We also evaluated fluid-overload complications as a safety outcome. Fluid overload was identified using three criteria: positive fluid balance with pleural effusion, detected clinically or by ultrasound, in the absence of hypoalbuminaemia; positive fluid balance with facial oedema and ultrasound evidence of fluid accumulation, including pleural effusion, gallbladder wall thickening ≥4 mm, or ascites; or receipt of diuretic therapy in the context of positive fluid balance. Positive fluid balance was defined as fluid intake exceeding output and was considered clinically significant when the imbalance exceeded 10%.

### Statistical analysis

Baseline characteristics, serotype distribution, clinical outcomes, and fluid-management variables were summarised by clinical management period. Continuous variables were described using medians and interquartile ranges or means and standard deviations, as appropriate; categorical variables were described using counts and percentages.

For patient-level cumulative outcomes, we estimated crude risks and crude risk differences using 2004–2008 as the reference period. Adjusted risk ratios were estimated using modified Poisson regression with robust standard errors. Main models included management period, age, and sex. Receipt of any IV fluid was analysed using modified Poisson regression with robust standard errors. Duration of IV therapy and illness day of first IV therapy were also compared across periods using linear regression. Main fluid-management models were adjusted for age, sex, and day of illness at admission.

For time-to-event analyses, participants with the outcome present on the first hospital day were excluded from the corresponding incident-outcome risk set. Kaplan–Meier curves were used to estimate cumulative progression probabilities through hospital day 7. Adjusted hazard ratios (aHRs) for progression during hospital days 2–7 were estimated using discrete-time complementary log-log regression (Supplementary Methods). To assess fluid overload, we restricted the analysis to participants who received IV fluid therapy during hospitalisation. The cumulative probability of fluid overload was estimated using the Kaplan–Meier method. Associations between clinical management period and the hazard of fluid overload were evaluated using discrete-time complementary log-log regression. Ninety-five percent confidence intervals were calculated using participant-clustered robust standard errors (Supplementary Methods).

To evaluate daily associations between IV fluid therapy and progression to severe outcomes, we fitted discrete-time hazard models restricted to the first five hospital days among participants who remained at risk. Models included same-day and previous-day IV fluid volume, hospital day, age, sex, illness day at admission, and warning signs, with participant-clustered robust standard errors. IV fluid volume was scaled per 10 mL/kg to aid interpretation.

Finally, to estimate the contribution of changes in IV fluid volume management to differences in shock risk across periods, we implemented a longitudinal interventional decomposition using parametric g-computation.^18–20^ This approach accommodates time-varying treatment and clinical histories and estimates cumulative risks under stochastic interventions on longitudinal treatment processes. We evaluated an intervention replacing the previous-day IV fluid process observed in 2004–2008 with that observed from 2021 onward, while retaining the remaining 2004–2008 management processes. The total effect was defined as the difference in standardised cumulative shock risk between the two period-specific management strategies, and the primary interventional indirect effect as the reduction in risk resulting from replacing the previous-day IV fluid process within the 2004–2008 management setting. Participants contributed person-days while at risk until incident shock or the end of hospital day 5. Point estimates were obtained using 300 Monte Carlo simulations. Ninety-five percent confidence intervals were calculated from 1000 participant-level non-parametric bootstrap replicates, with all nuisance models refitted and 300 Monte Carlo simulations performed within each replicate. Detailed estimand definitions, model specifications, calibration procedures, and sensitivity analyses are provided in the Supplementary Methods.

All analyses were performed in R. Statistical significance was defined using two-sided p-values <0.05.

### Ethics statement

The PDCS and the PDHS were reviewed and approved by the institutional review boards of the University of California, Berkeley (protocols 2010-09-2245 and 2010-06-1649, respectively) and the Nicaraguan Ministry of Health (NIC-MINSA/CNDR CIRE-09/03/07-008 and NIC-MINSA/CNDR CIRE-01/10/06-13, respectively). Parents or legal guardians of all subjects provided written informed consent, and subjects ≥6 years old provided assent.

## Results

The analytic cohort included 2,094 hospitalised paediatric dengue cases contributing 9,733 patient-days between November 2004 and January 2025 (Figure 1). Participants were distributed across four sequential dengue clinical management periods: 292 in 2004–2008, 755 in 2009–2015, 484 in 2016– 2020, and 563 from 2021 onward (Table 1). Age increased modestly across periods, from a median of 8 years in 2004–2008 to 11 years in the two most recent periods, while the sex distribution remained balanced. Circulating DENV serotypes varied substantially over time: DENV2 predominated in 2004– 2008 and 2016–2020, DENV3 in 2009–2012, DENV1 in 2013-2014 and circulation of DENV1, DENV3, and DENV4 from 2021onward, with a lower proportion of DENV2 cases.

**Figure 1.**
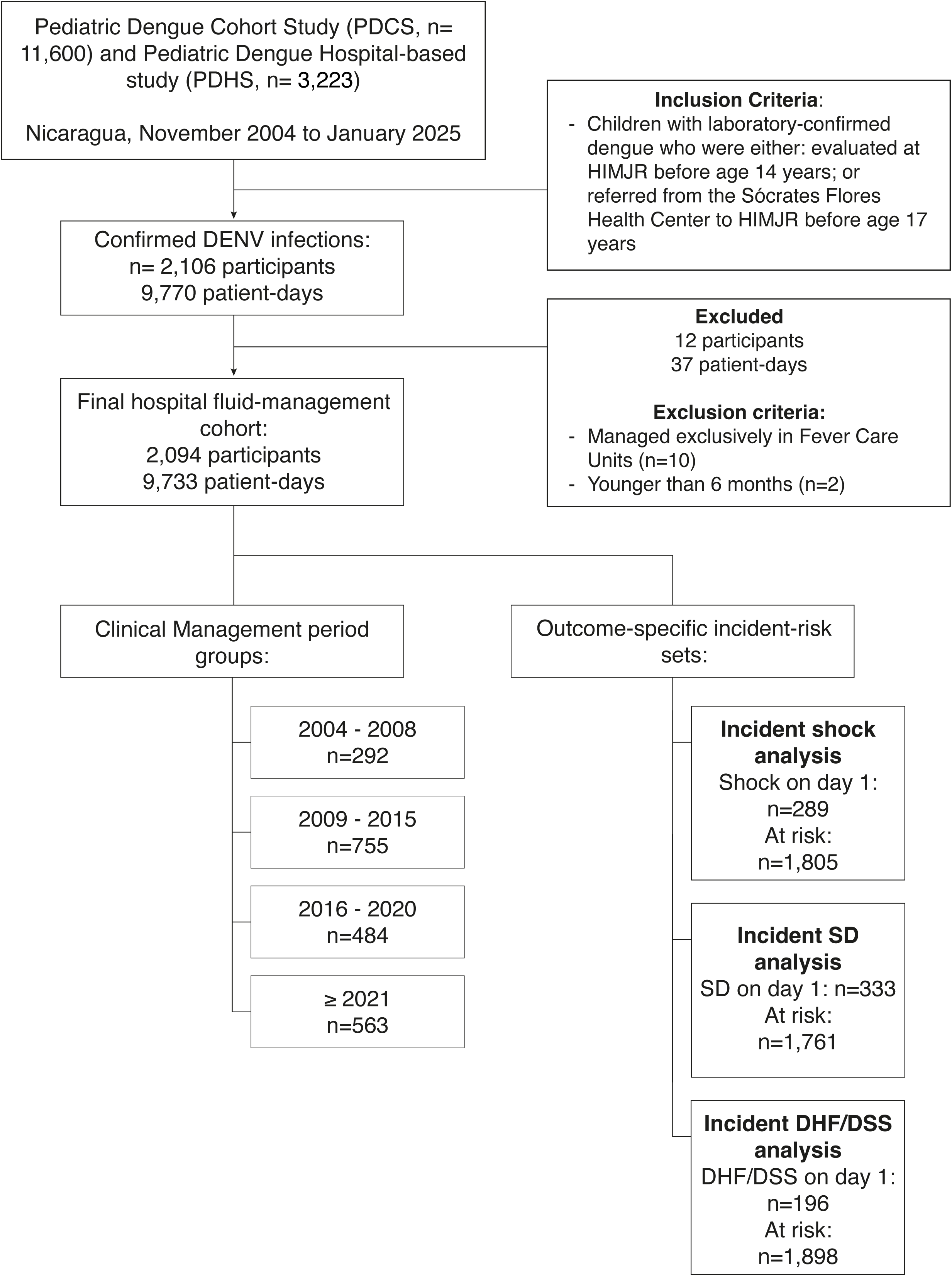
Study cohort and analytic structure. Participants were drawn from the Pediatric Dengue Hospital-based Study (PDHS) and the Pediatric Dengue Cohort Study (PDCS) in Nicaragua between November 2004 and January 2025. Eligible participants had laboratory-confirmed dengue and were either enrolled at the Hospital Infantil Manuel de Jesús Rivera (HIMJR) or referred from the Sócrates Flores Vivas Health Center to the HIMJR. After harmonisation of clinical, laboratory, and fluid-management records and exclusion criteria, the dataset included 2,094 participants contributing 9,733 patient-days. Participants with shock, severe dengue [SD] (WHO 2009), or dengue haemorrhagic fever/dengue shock syndrome [DHF/DSS] (WHO 1997) on the first day were excluded from the respective incident risk analysis.Outcome-specific risk sets overlap because eligibility was defined separately for each outcome.

**Table 1.** Participant characteristics and dengue severity according to management period.

|  | **Clinical Management Period** |  |  |  |
| **Characteristic** | **2004-2008**<sup>1</sup><br>n = 292 | **2009-2015**<sup>1</sup><br>n = 755 | **2016-2020**<sup>1</sup><br>n = 484 | **>=2021**<sup>1</sup><br>n = 563 |
|---|---|---|---|---|
| **Age, years** | 8.0 (5.0, 11.0) | 9.0 (6.0, 12.0) | 11.0 (8.0, 13.0) | 11.0 (8.0, 13.0) |
| **Sex** |  |  |  |  |
| Female | 145 (49.7%) | 376 (49.8%) | 225 (46.5%) | 268 (47.6%) |
| Male | 147 (50.3%) | 379 (50.2%) | 259 (53.5%) | 295 (52.4%) |
| **Illness day at admission** | 5.0 (4.0, 5.0) | 4.0 (3.0, 5.0) | 3.0 (2.0, 4.0) | 3.0 (2.0, 4.0) |
| **Length of hospital stay, days** | 4.0 (3.0, 5.0) | 4.0 (3.0, 5.0) | 5.0 (4.0, 6.0) | 5.0 (4.0, 6.0) |
| **DENV serotype** |  |  |  |  |
| Unknown | 26 (8.9%) | 95 (12.6%) | 28 (5.8%) | 45 (8.0%) |
| DENV1 | 32 (11.0%) | 177 (23.4%) | 0 (0.0%) | 115 (20.4%) |
| DENV2 | 148 (50.7%) | 71 (9.4%) | 456 (94.2%) | 11 (2.0%) |
| DENV3 | 86 (29.5%) | 411 (54.4%) | 0 (0.0%) | 220 (39.1%) |
| DENV4 | 0 (0.0%) | 1 (0.1%) | 0 (0.0%) | 172 (30.6%) |
| **Shock at admission** | 56 (19.2%) | 216 (28.6%) | 10 (2.1%) | 7 (1.2%) |
| **WHO 2009 severe dengue at admission**<sup>2</sup> | 74 (25.3%) | 235 (31.1%) | 16 (3.3%) | 8 (1.4%) |
| **DHF/DSS 1997 at admission**<sup>2</sup> | 99 (33.9%) | 49 (6.5%) | 41 (8.5%) | 7 (1.2%) |
| **WHO 2009 warning signs at admission**<sup>2</sup> | 266 (91.1%) | 559 (74.0%) | 392 (81.0%) | 448 (79.6%) |
| **Shock, cumulative**<sup>3</sup> | 75 (25.7%) | 243 (32.2%) | 17 (3.5%) | 13 (2.3%) |
| **WHO 2009 severe dengue, cumulative**<sup>3</sup> | 101 (34.6%) | 271 (35.9%) | 35 (7.2%) | 23 (4.1%) |
| **DHF/DSS 1997, cumulative**<sup>3</sup> | 142 (48.6%) | 143 (18.9%) | 125 (25.8%) | 40 (7.1%) |
| **WHO 2009 warning signs, cumulative**<sup>3</sup> | 288 (98.6%) | 722 (95.6%) | 468 (96.7%) | 525 (93.3%) |

<sup>1</sup>Data are n (%) or median (Q1, Q3).
<sup>2</sup>Admission characteristics and severity classifications refer to the first hospital day.
<sup>3</sup>Cumulative outcomes indicate occurrence at any time during hospitalisation, including events present on the first hospital day and those developing subsequently.
DENV=dengue virus. DF=Dengue Fever. DHF/DSS=Dengue Haemorrhagic Fever/dengue Shock Syndrome. WHO=World Health Organization.

Children were hospitalised progressively earlier in the course of illness as dengue management evolved. Median illness day at admission decreased from day 5 in 2004–2008 to day 3 from 2016 onward. In parallel, severe clinical outcomes present on the first hospital day declined markedly in the two most recent periods. Shock at admission decreased from 19·2% in 2004–2008 to 1·2% from 2021 onward, and WHO 2009 SD at admission decreased from 25·3% to 1·4% over the same periods (Table 1). Later illness day at admission was associated with higher risk of severe disease already present at the start of hospital care: after adjustment for age and sex, each additional illness day at admission was associated with higher risk of shock (RR 1·11, 95% CI 1·02–1·21), WHO 2009 SD (RR 1·14, 1.06– 1·23), and DHF/DSS (RR 2·13, 1·94–2·34).

To distinguish clinical deterioration during hospitalisation from severity present at admission, we constructed outcome-specific incident-risk sets by excluding children who had the corresponding outcome on the first hospital day. This yielded 1,805 children at risk for incident shock, 1,761 for incident WHO 2009 SD, and 1,898 for incident DHF/DSS. Progression to shock decreased across management periods: among children without shock on the first hospital day, subsequent shock occurred in 8·1% of participants in 2004–2008, 5·0% in 2009–2015, 1·5% in 2016–2020, and 1·1% from 2021 onward. In discrete-time complementary log-log models adjusted for age, sex, illness day at admission, and infecting serotype, the hazard of incident shock during hospitalisation was lower in all later management periods compared with 2004–2008: aHR 0·45 (95% CI 0·24–0·85) in 2009–2015, 0·06 (0·02–0·17) in 2016–2020, and 0·06 (0·02–0·21) from 2021 onward. Similar reductions were observed for WHO 2009 severe dengue and DHF/DSS (Figure 2).

**Figure 2.**
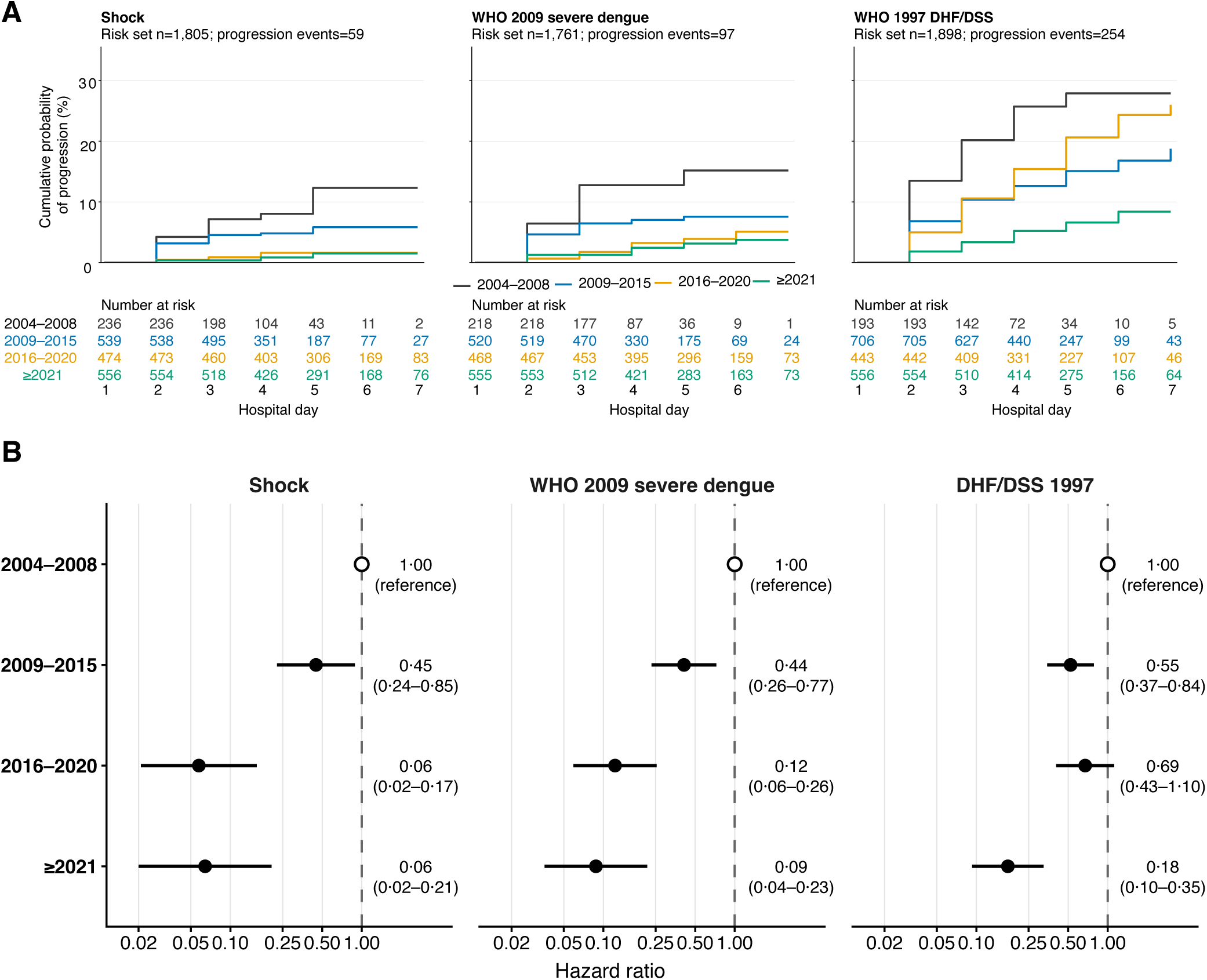
Progression to severe dengue outcomes across management periods. (A) Cumulative probability of progression to shock, WHO 2009 Severe Dengue, and WHO 1997 Dengue Haemorrhagic Fever/Dengue Shock Syndrome during the first 7 days of hospitalization. Participants with the corresponding outcome present on hospital day 1 were excluded from each outcome-specific risk set. Numbers below the plots indicate participants remaining at risk. (B) Adjusted hazard ratios (aHRs) for progression during hospital days 2–7, estimated using discrete-time complementary log-log regression, with 2004–2008 as the reference period. Models were adjusted for age, sex, illness day at admission, and DENV serotype, with hospital time modelled linearly and an interaction between illness day at admission and hospital time. Points represent aHRs and horizontal lines indicate 95% confidence intervals calculated using participant-clustered robust standard errors. Hazard ratios are displayed on a logarithmic scale. CI=confidence interval; DENV=dengue virus; DHF/DSS=dengue haemorrhagic fever/dengue shock syndrome; SD=severe dengue; WHO=World Health Organization.

IV fluid management changed substantially across periods (Table 2). The proportion of children receiving IV fluids increased from 39·7% in 2004–2008 to 89.3% in 2009–2015 and remained high in 2016–2020 (84·7%) and from 2021 onward (77·4%). Among children who received IV fluids, treatment was initiated progressively earlier: the median illness day of first IV fluid therapy decreased from day 5 in 2004–2008 to day 4 in 2009–2015 and day 3 from 2016 onward. In adjusted models, first IV fluid therapy occurred 0·85 days earlier in 2009–2015, 1·60 days earlier in 2016–2020, and 1·98 days earlier from 2021 onward, compared with 2004–2008. Total IV fluid volume among IV-treated children increased from a median of 19·9 mL/kg in 2004–2008 to 83·7 mL/kg in 2009–2015, peaked at 211·9 mL/kg in 2016–2020, and declined to 88·8 mL/kg from 2021 onward. Thus, the most recent period preserved earlier IV fluid initiation while using substantially lower total fluid volumes than the 2016–2020 period.

**Table 2.** Intravenous fluid therapy by study period.

|  | **Clinical Management Period** |  |  |  |
|  | **2004-2008**<br>n = 292<sup>1</sup> | **2009-2015**<br>n = 755<sup>1</sup> | **2016-2020**<br>n = 484<sup>1</sup> | **>=2021**<br>n = 563<sup>1</sup> |
|---|---|---|---|---|
| **Received IV fluid therapy**<sup>2</sup> | 116 (39.7%) | 674 (89.3%) | 410 (84.7%) | 436 (77.4%) |
| **Illness day of first IV fluid therapy** | 5.0 (4.0, 5.0) | 4.0 (3.0, 5.0) | 3.0 (2.0, 4.0) | 3.0 (2.0, 3.0) |
| **Duration of IV fluid therapy, days** | 4.0 (3.0, 5.0) | 4.0 (4.0, 5.0) | 5.0 (4.0, 6.0) | 5.0 (4.0, 6.0) |
| **Total IV fluids<sup>3</sup>** | 19.9 (9.6, 45.4) | 83.7 (47.6, 147.1) | 211.9 (124.7, 319.4) | 88.8 (53.8, 143.9) |
| **Maximum daily IV fluids<sup>3</sup>** | 16.0 (9.5, 39.6) | 48.4 (35.0, 61.2) | 74.3 (66.5, 95.7) | 47.1 (35.7, 60.0) |

**<sup>1</sup>** Data are n (%) or median (Q1, Q3).
<sup>2</sup>Receipt of IV fluid therapy is summarised among all participants within each management period. Illness day of first IV fluid therapy, duration of IV fluid therapy, total IV fluid volume, and maximum daily IV fluid volume are summarised among participants who received IV fluid therapy.
<sup>3</sup>Fluid volumes are expressed in mL/kg.
IV=intravenous.

Because most progression events occurred early after admission, we evaluated daily associations between IV fluid therapy and progression to severe outcomes during the first five days after admission. This interval captured all incident shock events, 93 of 97 incident WHO 2009 SD events, and 241 of 254 incident DHF/DSS events. In adjusted discrete-time person-day models, each additional 10 mL/kg of IV fluid on the previous day was associated with lower next-day odds of shock (OR 0·67, 95% CI 0·57–0·80) and WHO 2009 SD (OR 0·78, 0·67–0·90), but not DHF/DSS (OR 0·99, 0·93–1·05). By contrast, same-day IV fluid volume was positively associated with shock (OR 1·30, 95% CI 1·16– 1·46), WHO 2009 SD (OR 1·23, 1·12–1·35), and DHF/DSS (OR 1·12, 1·07–1·18), consistent with fluid escalation during concurrent clinical deterioration (Figure 3A).

**Figure 3.**
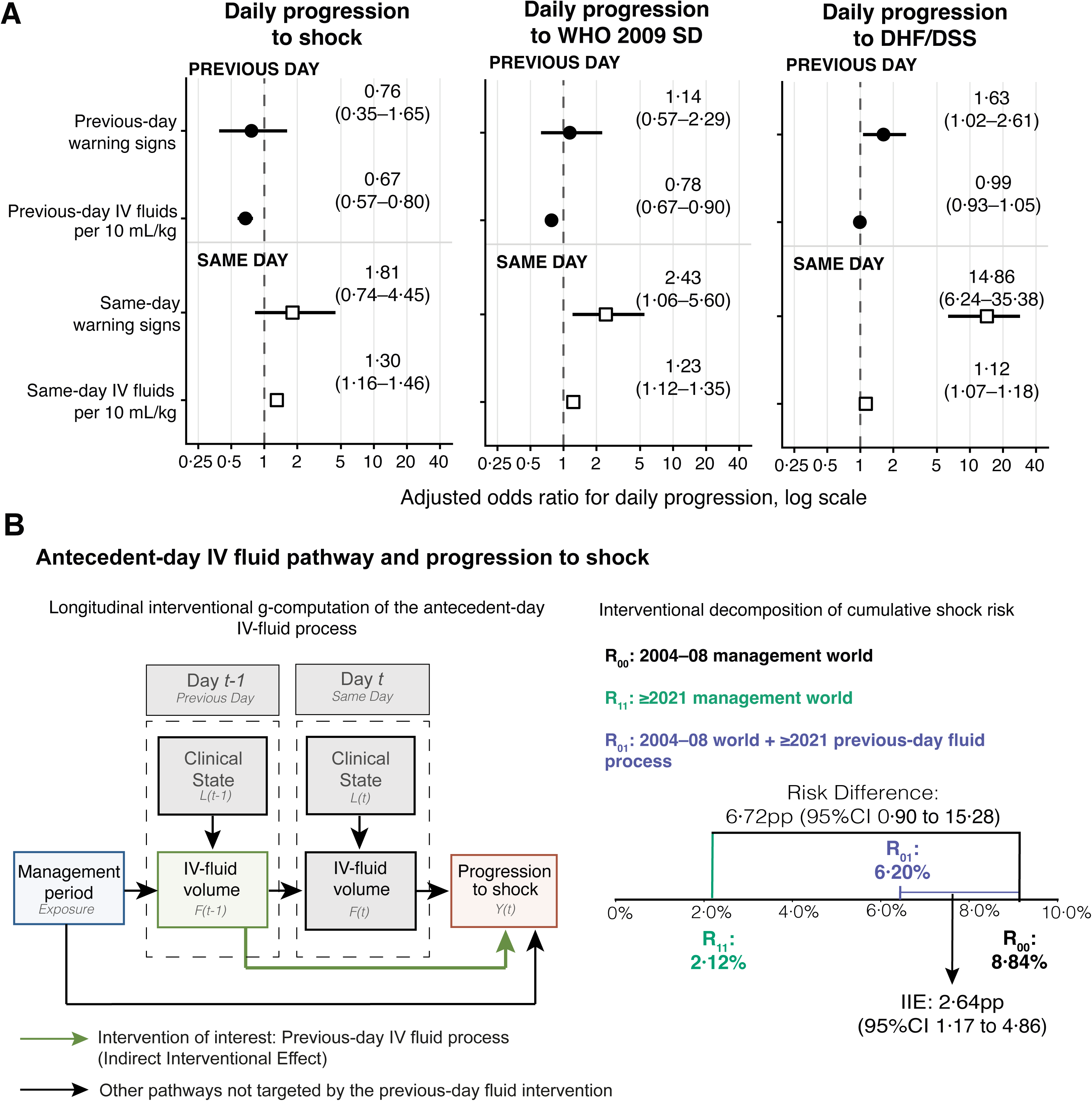
Temporal association of intravenous fluid administration with progression to severe dengue and interventional decomposition of cumulative shock risk. (A) Associations of previous-day and same-day warning signs and intravenous (IV) fluid volumes with progression to shock, WHO 2009 severe dengue (SD), and WHO 1997 dengue haemorrhagic fever/dengue shock syndrome (DHF/DSS). Adjusted odds ratios (ORs) were estimated using discrete-time logistic regression over hospital days 2–5. Participants with the corresponding outcome present on hospital day 1 were excluded from each outcome-specific risk set. Models included previous-day and same-day warning signs, indicators of IV-fluid administration and IV-fluid volumes on both days, and were adjusted for age, sex, illness day at admission, and hospital day modelled categorically. IV-fluid volume associations are expressed per 10 mL/kg. Points represent adjusted ORs, and horizontal lines indicate 95% confidence intervals calculated using participant-clustered robust standard errors. Odds ratios are displayed on a logarithmic scale. (B) Longitudinal interventional g-computation analysis of the contribution of the previous-day IV-fluid process to cumulative shock risk. The schematic shows the time-varying structure of the analysis, in which management period, evolving clinical state, previous-day IV-fluid volume, current-day IV-fluid volume, and subsequent progression to shock are represented sequentially. The highlighted pathway denotes the previous-day IV-fluid process targeted in the interventional decomposition. Standardized cumulative shock risk was 8.84% under the 2004–08 management world (R_00_) and 2.12% under the ≥2021 management world (R_11_), corresponding to total risk difference of 6.72 percentage points. The hybrid risk (R_01_=6 ·20%) represents the 2004-2008 management world with the previous-day IV-fluid process drawn from the ≥2021 period. The primary earlier-world interventional indirect effect was defined as R_00_ – R_01_ and was 2·64 percentage points, representing the change in cumulative shock risk associated with replacing only the previous-day IV-fluid process while retaining the remaining 2004–08 management-world processes. Confidence intervals were obtained by participant-level bootstrap resampling. DHF/DSS: Dengue Haemorrhagic Fever/Dengue Shock Syndrome; IIE: interventional indirect effect; IV: intravenous; SD: Severe Dengue; WHO: World Health Organization.

Next, we used the longitudinal structure of the data to estimate the extent to which changes in IV fluid volume strategy accounted for the decline in shock progression from 2004–2008 to the most recent clinical management period. Using interventional decomposition via g computation, we simulated counterfactual shock risk over the first five hospital days under the previous-day IV fluid strategy observed in 2004–2008 and the previous-day IV fluid strategy observed from 2021 onward, while accounting for the time-varying relationship between fluids, warning signs, and subsequent shock. The simulated risk of shock was 8·84% under the 2004–2008 strategy and 2·12% under the ≥2021 strategy, corresponding to a total risk reduction of 6·72 (95% CI 0·90–15·28). When the ≥2021 previous-day IV-fluid process was introduced into the 2004–2008 management world while retaining the remaining 2004–2008 management processes, standardized shock risk decreased from 8·84% to 6·20%, corresponding to an absolute reduction of 2·64 percentage points (95% CI 1·17–4·86; Figure 3B). Thus, replacing the 2004–2008 previous-day IV-fluid process with that observed from 2021 onward was associated with a lower risk of shock within the 2004–2008 management setting.

Finally, to evaluate the safety profile of evolving dengue management, we examined fluid overload among hospitalised children who received IV fluid therapy (Figure 4). Fluid overload was most frequent in 2004–2008, occurring in 31 of 116 IV-treated children (26·7%), and was substantially less frequent in later periods: 40 of 674 (5·9%) in 2009–2015, 37 of 410 (9·0%) in 2016–2020, and 9 of 436 (2·1%) from 2021 onward. Development of fluid overload was associated with longer hospitalisation. Median length of stay was 6 days among children with fluid overload compared with 5 days among those without fluid overload (p<0·001). In adjusted linear models, fluid overload was associated with 1·38 additional hospital days (95% CI 1·12-1·64), corresponding to a 30% longer mean length of stay. In discrete-time complementary log-log models adjusted for age, sex, and illness day at admission, the hazard of fluid overload was lower in all later periods than in 2004–2008 (Figure 4). The lowest fluid-overload burden occurred from 2021 onward, when early IV fluid initiation was maintained but total IV fluid volumes were substantially lower than in 2016–2020, without an apparent rebound increase in severe outcomes.

**Figure 4.**
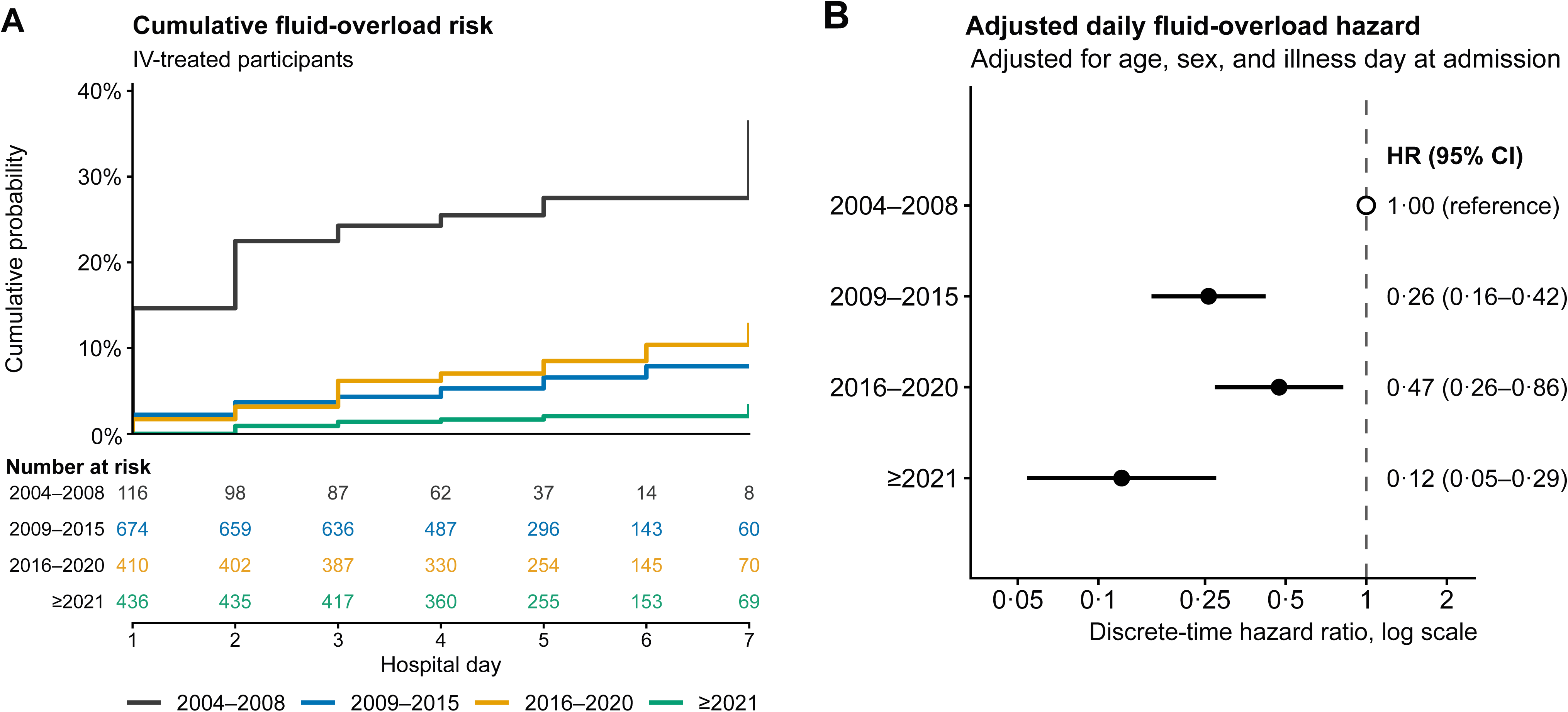
Risk of fluid overload across dengue management periods among participants who received intravenous fluids. (A) Observed cumulative probability of fluid overload from hospital admission through hospital day 7, estimated as one minus the Kaplan–Meier survival function. Curves represent management periods, and the table shows the number of participants remaining at risk at the start of each hospital day. (B) Adjusted discrete-time hazard ratios and 95% confidence intervals for fluid overload, estimated using a complementary log-log model with hospital day modeled categorically and adjustment for age, sex, and illness day at admission. The 2004–2008 period was the reference. The dashed vertical line indicates a hazard ratio of 1.

## Discussion

In this 20-year longitudinal analysis of paediatric dengue care in Nicaragua, sequential changes in clinical management were associated with large and sustained reductions in progression to severe outcomes, accompanied by a marked decline in fluid overload. Here, we provide real-world evidence that fluid management, when implemented as part of an integrated clinical strategy including early detection and intervention, structured triage, close monitoring, timely IV fluid initiation, and active titration, is associated with lower risk of progression to severe disease during hospitalisation.

Previous RCTs and observational studies have established IV fluid therapy as the cornerstone of dengue severity management. RCTs have mainly enrolled children already presenting with DSS and compared resuscitation fluids assessing physiologic endpoints, recurrent shock, and rescue-fluid requirements.^7,8,11^ Retrospective observational studies have similarly evaluated crystalloid, colloid, and mixed-fluid strategies among patients with established DSS in relation to ventilation, recurrent shock, length of hospital stay, and costs.^9,21^ Overall, these studies have shown that colloids may accelerate haemodynamic recovery and reduce recurrent shock in selected children with DSS,^11^ but without consistent superiority to crystalloids,^7,8,11^ and with greater need for ventilatory support, longer hospitalisation, and higher costs. ^9,21^ By leveraging the prospective and longitudinal nature of our study, we extend this evidence upstream. We show that in children without severe disease at admission, a crystalloid-based strategy with active volume adjustments was associated with lower risk of progression to shock or WHO 2009 SD.

Importantly, although changes in fluid management contributed to the observed improvements, they likely acted within a broader evolution of dengue care. In our interventional decomposition analyses, prior-day fluid exposure explained part of the reduction in subsequent severe outcomes across management periods, suggesting that other components of the clinical strategy also contributed. These elements included earlier presentation in the illness course, structured warning-sign triage, closer inpatient monitoring, earlier recognition of plasma leakage, and progressive refinement of fluid escalation and de-escalation practices. This is consistent with implementation studies showing that organised dengue care strategies, dedicated clinical teams, and structured monitoring can reduce IV fluid duration, hospital stay, transfusion, and ICU use.^22^

In addition, our findings highlight the therapeutic balance required in dengue fluid management. Fluid requirements vary across illness days and disease severity.^10^ Exceeding recommended volumes during the critical phase has been associated with fluid overload,^23^ and liberal fluid strategies have been linked to worse outcomes, longer hospitalisation, and higher costs.^9^ In our study, fluid volume refinements in the most recent period were accompanied by the lowest observed burden of fluid overload, without an apparent rebound in progression to shock or WHO 2009 SD, supporting a dengue fluid-management strategy centred on timely initiation, close monitoring, and active volume adjustment.

Nevertheless, our study has limitations. First, clinical management changes occurred sequentially over calendar time and were not randomly assigned; randomisation was neither feasible nor ethical because these changes reflected evolving national standards of care. Although analyses accounted for age, sex, illness day at presentation, and circulating DENV serotype, residual confounding by epidemic context, admission practices, or other unmeasured changes in supportive care remains possible. Second, each management period represented a bundle of changes, including triage, monitoring, and fluid initiation, escalation, and de-escalation practices, making it difficult to isolate the effect of any single component. However, the prospective follow-up and detailed patient-day characterisation allowed us to examine longitudinal relationships between prior-day fluid volume, evolving clinical status, and subsequent progression to severe disease. Finally, the g-computation estimates depend on measured covariates and should be interpreted as model-based interventional decompositions rather than proof of a single biological mechanism.

Despite these limitations, our findings have relevant implications for care of children with dengue. First, we show that fluid therapy is important not only for resuscitation of DSS but also for preventing progression to severe outcomes. Second, we show that changes in fluid management practices accounted for a part of the reduction in progression to severe disease, underscoring the importance of the broader clinical context in which fluid management decisions are made. Third, our results indicate that crystalloid-based therapy, when paired with active monitoring and titration, can reduce progression to severe disease while minimising fluid-related harm. This real-world perspective is particularly relevant for hospitals in endemic regions, where dengue care must be delivered repeatedly, at scale, and often under substantial epidemic pressure.

In the absence of a specific antiviral therapy, supportive care remains the main modifiable determinant of dengue severity outcomes. Our results show that optimal fluid management can reduce progression to severe disease and depends not only on fluid volumes, but also on the system capacity to recognise risk early, observe children during the critical phase, monitor physiology and fluid balance, and adjust therapy dynamically. Guidelines should therefore be implemented as care systems rather than as fluid algorithms alone. In endemic paediatric settings, early recognition and physiology-guided crystalloid titration, embedded within structured monitoring and reassessment, may reduce progression to dengue severity while minimising iatrogenic harm.

## Data Availability

De-identified individual participant data underlying the findings of this study, including relevant demographic, clinical, laboratory, and longitudinal intravenous fluid-management variables, may be made available to qualified researchers upon reasonable request to the corresponding author. Data sharing will be subject to approval by the participating institutions, applicable ethical and regulatory requirements, and execution of an appropriate data-use agreement. The data dictionary and statistical analysis code will also be available upon reasonable request. No directly identifying participant information will be shared.

## Contributors

FN, JACO, EH, and AB contributed to study conceptualisation and design. FN coordinated the clinical aspects of the study and contributed to supervision of data collection and the interpretation of changes in dengue management practices across study periods. JACO developed the statistical analysis plan, harmonised the analytical datasets, performed the statistical analyses, prepared the figures, and drafted the manuscript. MP contributed to clinical study implementation, data acquisition, and interpretation of clinical management practices. GVA and CM contributed to clinical database management, data curation, and quality control. SO contributed to clinical investigation, data acquisition, and study implementation. JVZ contributed to statistical methodology, evaluation of analytical approaches, and interpretation of findings. EV, KS, and KG contributed to laboratory investigations, data acquisition, and quality assurance. JGJ contributed to data interpretation. GK contributed to the coordination and implementation of the paediatric dengue studies and supervision of data collection. EH and AB provided scientific oversight, contributed to study design and interpretation, and secured funding.

JACO, AB, FN, MP, JVZ, JJ, SO and EH contributed to the first draft; JACO performed substantive revisions, and all authors critically reviewed the manuscript and approved the final version.

JACO, FN, MP, CM accessed and verified the underlying data. All authors had full access to the study data and accepted responsibility for the decision to submit the manuscript for publication.

## Acknowledgments

This work was supported by the National Institute for Allergy and Infectious Disease of the National Institutes of Health (grants P01 AI106695 to E.H.). The Nicaraguan cohort and hospital studies were supported by grants R01 AI099631 (AB), P01 AI106695 (EH), U01 AI153416 (EH), U19 AI118610 (EH). R42 AI062100 (EH), and U54 AI065359 (AB; Program Director Alan Barbour) and contracts BAA-NIAID-DAIT-NIHAI2009061 (EH, AB; Program Director Mark Loeb) and HHSN26620040001C (EH; Program Director Bruce Birren) from the National Institute of Allergy and Infectious Diseases of the National Institutes of Health, the VE-1 (PDVI) grant from the Bill and Melinda Gates Foundation (BMGF), and the FIRST grant from the BMGF and the Instituto Carlos Slim de la Salud (EH; Program Director Jaime Sepulveda). All work in Nicaragua funded by P01 AI106695 and U01 AI153416 was completed by January 2025.

We thank the children and families who participated in the Pediatric Dengue Cohort Study and Pediatric Dengue Hospital-based Study over the past two decades. We also acknowledge the clinical, laboratory, and data-management teams at the Hospital Infantil Manuel de Jesús Rivera, the Sócrates Flores Vivas Health Center, and the Nicaraguan Ministry of Health for their contributions to patient care, surveillance, and sustained clinical and laboratory data collection.

Use of artificial intelligence: ChatGPT (OpenAI) was used to assist with the refinement of statistical analysis code. All AI-assisted outputs were reviewed and validated by the authors, who take full responsibility for the final content.

---

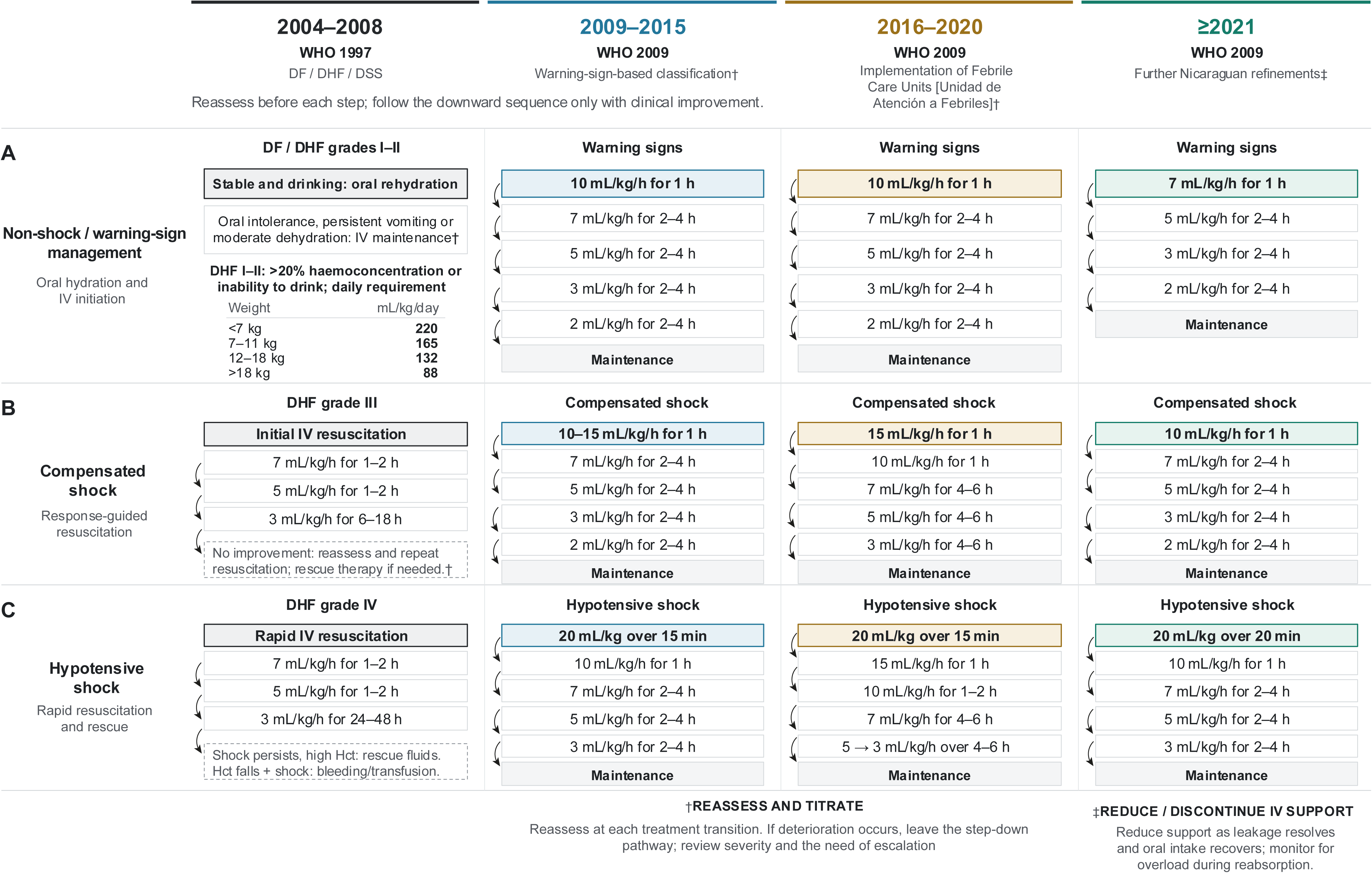

