## Supplemental Material for "Integrated fluid management in paediatric dengue care and reduced progression to shock and fluid overload: a 20-year longitudinal study in Nicaragua"

**Supplementary Methods**

**Study setting and source populations**

The Pediatric Dengue Cohort Study (PDCS)^13^ is an ongoing prospective cohort established in 2004 at the Sócrates Flores Vivas Health Center (HCSFV), the primary health-care facility for District II of Managua and part of the Municipal Health System of Managua. District II comprises 18 neighbourhoods spanning predominantly low- to middle-socioeconomic settings, and the HCSFV serves approximately 62,000 residents. The PDCS follows approximately 4,000 active participants annually and has enrolled more than 11,600 children since its inception. To preserve the age distribution of the cohort, approximately 300 two-year-old children, together with children aged 3–11 years as required, are enrolled each year. The upper age limit was extended to 15 years in 2018, 16 years in 2019, and 17 years in 2022.

PDCS participants receive free medical care from study physicians at the HCSFV, with continuous access to study-supported clinical evaluation. Families are encouraged to present at the onset of illness, and symptomatic infections are identified through enhanced passive surveillance complemented by periodic home visits. Children requiring hospital-level care are referred and transferred with assistance from study personnel to the Hospital Infantil Manuel de Jesús Rivera (HIMJR), Nicaragua's national paediatric reference hospital and the hospital site of the companion Paediatric Dengue Hospital-based study (PDHS). Approximately 97% of symptomatic PDCS cases present to the HCSFV within the first 3 days of illness, providing an established pathway for early clinical recognition, longitudinal assessment, and referral when hospitalisation is required.

Children presenting with fever and, from July 2016 onward, children presenting with rash, are evaluated for dengue, Zika, and chikungunya. For suspected acute arboviral illness, an acute specimen is generally collected during days 0–5 after symptom onset and a convalescent specimen during days 14–21. Convalescent samples are obtained for approximately 94% of symptomatic cases. Annual healthy blood samples are also collected from cohort participants, although these surveillance samples were not used to define the hospital-based outcomes in the present analysis.

The Pediatric Dengue Hospital-based Study (PDHS)^12,14^ was initiated in 2005 at the HIMJR and prospectively enrols children evaluated for suspected dengue or other arboviral infections. Children are eligible for evaluation when presenting 1–7 days after symptom onset with a compatible clinical syndrome. The clinical screening definition includes either at least one dengue-compatible manifestation, such as headache, arthralgia, myalgia, retro-orbital pain, a positive tourniquet test, petechiae, or bleeding, or rash accompanied by at least two compatible manifestations, including fever, conjunctivitis, arthralgia, myalgia, or peri-articular oedema.

Blood is collected at presentation during the acute illness and, where applicable, on subsequent hospital days, with an early convalescent specimen obtained approximately 14-28 days after illness onset. Participants are followed prospectively throughout hospitalisation. Clinical information, including approximately 150 variables, and fluid intake and output are recorded every 12 h. After systematic review by a clinical supervisor, data are digitised using double-data entry procedures, with quality-control checks performed daily and weekly. Demographic and epidemiological characteristics are recorded using standardised questionnaires. These longitudinal clinical, laboratory, and fluid-management data form the basis of the patient-day dataset used in the present analysis.

**Participant recruitment and analytic cohort**

For the present study, we identified children aged 6 months to 17 years with laboratory-confirmed dengue who received hospital care at the HIMJR between Nov 23, 2004, and Jan 31, 2025. Hospitalised participants entered the study population through two complementary pathways: direct enrolment in the PDHS at the HIMJR or referral to the HIMJR after evaluation and follow-up through the PDCS at the HCSFV.

A total of 2,106 participants with laboratory-confirmed dengue, contributing 9,770 patient-days, were initially identified. Twelve participants were excluded: ten children managed exclusively in Fever Care Units without subsequent HIMJR hospitalisation and two children younger than 6 months. The final analytic cohort therefore comprised 2,094 hospitalised children contributing 9,733 patient-days.

Because the objective of the study was to evaluate progression during hospitalisation, outcome-specific incident-risk sets were defined after cohort assembly. Children with shock, WHO 2009 severe dengue, or WHO 1997 DHF/DSS on the first hospital day were excluded only from the corresponding incident-outcome analysis and remained eligible for analyses of other outcomes when appropriate.

**Laboratory confirmation of dengue infection**

Suspected arboviral infections were evaluated using molecular, virological, and serological methods applied to acute and convalescent specimens. Acute samples were collected at first clinical presentation, with most PDCS specimens obtained within the first 72 h after symptom onset. Convalescent samples were collected approximately 14–21 days after illness onset in the PDCS and approximately 14–28 days after illness onset in the PDHS.

Dengue infection was laboratory confirmed by one or more of the following: detection of DENV RNA by reverse-transcription PCR (RT-PCR); isolation of DENV from an acute-phase specimen; seroconversion detected by DENV IgM antibody-capture ELISA (MAC-ELISA); or a four-fold or greater increase in DENV-specific antibody titre measured by inhibition ELISA in paired acute and convalescent sera.

During periods of concurrent circulation of DENV, ZIKV, and CHIKV, molecular and serological testing was used to distinguish the infecting arbovirus whenever possible. The infecting virus was assigned on the basis of RT-PCR or virus-isolation results when available, with paired serological testing used for laboratory confirmation in molecularly negative cases.

DENV serotype was determined from molecularly positive specimens when sufficient material was available. Participants with laboratory-confirmed dengue for whom infecting serotype could not be established were retained in the analysis and classified as having unknown DENV serotype.

**Severe dengue disease definition**

Severe dengue (SD) was defined using the WHO2009 criteria.^3^ SD was defined as the presence of plasma leakage leading to shock or respiratory distress, severe bleeding, or severe organ involvement, including AST or ALT ≥1000 IU/L, impaired consciousness, or cardiac dysfunction. Symptomatic DENV-infected participants who did not meet criteria for WHO2009 SD were classified as having dengue without warning signs (DWoWS) or dengue with warning signs (DWWS). Dengue Hemorrhagic Fever/Dengue shock syndrome (DHF/DSS) was defined using the WHO1997 criteria.^6^ DHF was defined as experiencing at least one of each of the following three criteria: 1) hemorrhagic manifestations defined as the presence of at least one of the next manifestations: [i) positive tourniquet test, ii) ecchymosis, petechia, hematoma, purpura, iii) bleeding at injection site, hypermenorrhea or vaginal bleeding, subconjunctival hemorrhage, hematuria, hemoptysis, bleeding gums or nose, iv) hematemesis or melena], 2) thrombocytopenia defined as platelet count <100,000 platelets per mm3, 3) evidence of plasma leakage as a result of increased vascular permeability defined as [i) age and sex-specific elevated hematocrit, or ii) >20% hemoconcentration, or iii) pleural effusion, or iv) ascites, v) hypoproteinemia or hypoalbuminemia, or vi) edema]. DSS was defined as cases meeting criteria for DHF and at least one of each of the following criteria: 1) i) age-specific hypotension or ii) narrow pulse pressure <20 mmHg), and 2) i) cold, clammy skin and restlessness or ii) rapid and weak pulse. Symptomatic participants infected with dengue who did not meet the criteria for severe disease were categorized as having Dengue Fever (DF).

**Procedures**

During 2004–2008, dengue management followed the WHO 1997 classification framework. Children were classified as DF or DHF/DSS. Oral rehydration was used as first-line therapy in clinically stable children. IV fluids were generally initiated when children met criteria for DHF/DSS or showed evidence of haemodynamic compromise. Escalation of IV fluids was more closely linked to established plasma leakage or shock, rather than early warning signs. Monitoring focused on clinical evolution, haemodynamic status, haematocrit, platelet count, and recognition of progression to DHF/DSS.

During 2009–2015, following adoption of the WHO 2009 dengue guidelines, management shifted toward earlier triage based on warning signs and risk stratification. Children were classified as dengue without warning signs (DWoWS), dengue with warning signs (DWWS), or SD. IV fluid therapy was initiated at the onset of warning signs or evidence of evolving plasma leakage, before progression to overt shock. Fluid therapy followed structured step-down regimens guided by clinical response, haemodynamic status, urine output, haematocrit trends, and resolution or progression of warning signs. This period therefore represented a shift from rescue-oriented fluid therapy toward earlier supportive intervention.

During 2016–2020, local implementation was strengthened through Fever Care Units, which enabled short-term observation in primary care settings for up to 24 hours with repeated clinical (every hour) and laboratory reassessment before transfer to HIMJR when indicated. These units increased opportunities for early recognition of warning signs, serial monitoring, and earlier initiation of IV fluids. Protocols during this period emphasised higher initial resuscitation volumes and longer IV therapy, with continued reassessment of haemodynamic status, haematocrit, platelet count, urine output, and markers of plasma leakage. This period represented the most intensive IV fluid strategy, combining early initiation with higher total fluid exposure.

From 2021 onward, local protocols were refined to maintain early recognition and early initiation of IV fluids while reducing the risk of fluid overload. Initial IV fluid volumes were reduced, escalation rates were slowed, and fluid titration was guided by frequent reassessment of haemodynamic status, clinical warning signs, haematocrit trends, urine output, and evidence of plasma leakage. De-escalation was encouraged when perfusion improved, warning signs stabilised, haematocrit trends suggested reduced leakage, or signs of fluid accumulation emerged. This period therefore represented a conservative strategy designed to preserve the benefits of early supportive care while reducing potential fluid overload.

The characteristics of fluid therapy monitoring and adjustment, as well as the main operational characteristics of dengue care are presented in the Supplementary Table 1 and Supplementary Figure 1.

**Time to event analysis**

For time-to-event analyses, participants with the outcome present on the first hospital day were excluded from the corresponding incident-outcome risk set. Kaplan–Meier curves were used to estimate cumulative progression probabilities through hospital day 7. Adjusted hazard ratios (aHRs) for progression during hospital days 2–7 were estimated using discrete-time complementary log-log regression. Models were adjusted for management period, age, sex, illness day at admission, and infecting DENV serotype, including an interaction between illness day at admission and hospital time. Ninety-five percent confidence intervals were calculated using participant-clustered robust standard errors.

To assess fluid overload, we restricted the analysis to participants who received IV fluid therapy during hospitalisation. The cumulative probability of fluid overload was estimated using the Kaplan–Meier method. Associations between clinical management period and the hazard of fluid overload were evaluated using discrete-time complementary log-log regression. Hospital day was modelled categorically, and models were adjusted for age, sex, and illness day at admission. Ninety-five percent confidence intervals were calculated using participant-clustered robust standard errors.

**Longitudinal interventional decomposition**

We used longitudinal parametric g-computation to evaluate the extent to which differences in the risk of incident shock across dengue-management periods could be attributed to changes in the previous-day IV-fluid process. The analysis was formulated within an interventional-effect framework for longitudinal mediators, in which the mediator intervention is defined through the distribution of the entire time-varying IV-fluid trajectory rather than through deterministic assignment of a single mediator value. This approach allowed IV-fluid management to evolve over hospitalisation in response to each participant's preceding clinical history while preserving the temporal ordering of treatment, warning signs, and shock.^18-20^

The longitudinal dataset was organised by hospital day. For each participant, the observed history included baseline characteristics, admission warning-sign status, daily receipt of IV fluid, IV-fluid volume, time-varying warning signs, and incident shock. IV-fluid volume was expressed in mL/kg/day. The treatment process was represented using a two-part model comprising: (1) the probability of receiving any IV fluid on a given hospital day and (2) the amount of IV fluid administered conditional on receiving a positive volume. This representation accommodated both patient-days without IV-fluid administration and the continuous, right-skewed distribution of positive fluid volumes.

The temporal sequence of the longitudinal data-generating system was specified so that the first fluid decision was informed by the clinical information available at admission. Admission warning signs were therefore treated as part of the baseline history and used to initialise the lagged warning-sign history for hospital day 1. On subsequent hospital days, the simulated history was updated recursively using the warning-sign and fluid history generated on preceding days.

We estimated four standardised counterfactual cumulative risks of shock. These risks combined two components that could be drawn from either the earlier (2004-2008) or the later clinical management period (≥2021): (1) the outcome and current-day management process and (2) the previous-day IV-fluid process. We denote these risks as R_00_, R_01_, R_10_, and R_11_, where the first number of the subscript indicates the management period governing the outcome and current-day process and the second number indicates the management period governing the previous-day IV-fluid process. Thus:

- R_00_ is the estimated shock risk when both the outcome/current-day process and the previous-day IV-fluid process follow the earlier management period;

- R_01_ is the estimated shock risk when the outcome/current-day process remains that of the earlier period, but the previous-day IV-fluid process is replaced by that of the later period;

- R_10_ is the estimated shock risk when the outcome/current-day process follows the later period, but the previous-day IV-fluid process is replaced by that of the earlier period; and

- R_11_ is the estimated shock risk when both processes follow the later management period.

The total role-based contrast was defined as R_00_ – R_11_, representing the difference in cumulative shock risk between the fully earlier and fully later management worlds.

Our primary interventional indirect effect was defined in the earlier outcome/current-day management world as R_00_ – R_01_. Conceptually, this asks: among patients otherwise governed by the earlier management system, how much would the estimated risk of shock change if only the previous-day IV-fluid process were replaced by the process observed in the later management period? We refer to this as the earlier-world interventional indirect effect. The corresponding earlier-world remaining effect was R_01_ – R_11_. We also estimated the analogous indirect effect in the later outcome/current-day management world, R_10_ – R_11_. This quantity asked the complementary question: among patients otherwise governed by the later management system, how much would the estimated risk change if their previous-day IV-fluid process were replaced by that of the earlier period? Because the estimated contribution of the fluid process can depend on which management world provides the surrounding outcome and current-day process, the earlier-world and later-world indirect effects need not be identical.

To provide a decomposition that did not privilege either ordering, we additionally calculated a Shapley-averaged indirect effect. This was defined as the average of the indirect effect evaluated in the earlier world and the indirect effect evaluated in the later world. The Shapley estimate asks the fluid process to enter the decomposition in both possible orders —once against the earlier management background and once against the later management background—and then gives equal weight to the two resulting contributions. The corresponding Shapley-averaged remaining effect was defined analogously as the average contribution of all other differences between management periods across the same two orderings.

This decomposition was used to separate the portion of the management-period difference in shock risk associated with changes in the previous-day IV-fluid process from the portion associated with all other changes in the longitudinal management system, without invoking natural direct or indirect effects or requiring the mediator trajectory to be fixed to a single deterministic value.

**Nuisance-model specification**

Four nuisance models were used to represent the observed longitudinal data-generating process: the probability of any IV-fluid administration, the amount of positive IV-fluid administration, the occurrence of time-varying warning signs, and the discrete-time hazard of incident shock.

The probability of receiving any IV fluid on hospital day (t), denoted (A_t_), was modelled using logistic regression. The final model included management period, hospital day, an interaction between management period and hospital day, the previous-day IV-fluid volume, an interaction between management period and previous-day fluid volume, previous-day warning-sign status, and the prespecified baseline covariates.

Among patient-days with positive IV-fluid administration, the conditional distribution of IV-fluid volume, (M_t_), was modelled on the logarithmic scale. The conditional mean model included management period, hospital day, previous-day IV-fluid volume, previous-day warning-sign status, and the prespecified baseline covariates. To avoid imposing a common parametric residual distribution across management periods, stochastic positive-fluid values were generated by resampling empirical residuals within management period and adding the sampled residual to the model-predicted conditional mean before back-transformation to the original mL/kg/day scale.

Time-varying warning-sign status, (L_t_), was modelled using logistic regression. The model included management period, hospital day, current-day IV-fluid volume, previous-day IV-fluid volume, previous-day warning-sign status, and the prespecified baseline covariates. Admission warning signs were used as the preceding warning-sign state when generating the hospital day 1 fluid trajectory.

Incident shock was represented using a discrete-time logistic hazard model. The final shock model included management period, categorical hospital day, current-day IV-fluid volume, previous-day IV-fluid volume, previous-day warning-sign status, and the prespecified baseline covariates. Both current-day and previous-day IV-fluid volumes were retained because the daily resolution of the available data did not permit finer temporal separation of fluid administration from changes in haemodynamic status occurring within the same hospital day. Consequently, current-day fluid was considered part of the observed daily history required to reproduce the longitudinal management process.

The common baseline adjustment set comprised age, sex, DENV serotype, admission haematocrit, admission tachycardia, and illness day at admission. Admission haematocrit was required to be observed for inclusion in the g-computation analysis. Participants with laboratory-confirmed dengue for whom DENV serotype could not be determined were retained using the corresponding unknown-serotype category.

**Selection and calibration of nuisance models**

Nuisance-model specifications were selected before estimation of the interventional effects. Candidate models were compared using participant-level cross-validation together with recursive natural-course simulation. For each longitudinal process, progressively more flexible candidate models were evaluated only when they addressed a prespecified source of potential misspecification. Candidate extensions included nonlinear functions of previous fluid volume, additional interactions between management period and hospital day, and indicators of the preceding treatment state. More complex models were retained only when they produced a meaningful improvement in out-of-sample prediction or in the ability of the recursively simulated natural course to reproduce the observed longitudinal data.

Natural-course calibration was assessed by simulating each participant's longitudinal trajectory under the observed management-period mechanism and comparing the resulting population-level distributions with their observed counterparts. Calibration assessment included daily probabilities of IV-fluid administration, the distribution of positive fluid volumes, warning-sign prevalence, and cumulative or daily shock risk. Particular attention was given to the upper tail of the IV-fluid distribution and to systematic discrepancies that accumulated across hospital days, because relatively small one-step prediction errors can become amplified when nuisance models are used recursively.

**Positivity and longitudinal support diagnostics**

Positivity for the longitudinal IV-fluid mediator was assessed using complementary empirical and model-based diagnostics. We first examined observed marginal support for the two-part fluid process by management period and hospital day. For the binary any-IV component, we tabulated patient-days with and without IV-fluid administration within each management-period–day stratum. Support was classified as good when both treatment states contained at least 20 observations, limited when the smaller treatment-state count was 10–19, and sparse when it was <10. For the positive-fluid component, we examined the number and distribution of positive fluid observations within each management-period–day stratum. Support was classified as good with ≥50 positive observations, limited with 20–49, and sparse with <20.

We next evaluated history-specific observed support. Patient-days were cross-classified by management period, hospital day, previous-day warning-sign status, and previous-day IV-fluid history. Previous-day fluid exposure was categorised as zero, lower positive, or higher positive volume, with positive volumes divided at the median of the observed positive-fluid distribution. These analyses identified longitudinal histories for which subsequent IV-fluid decisions were supported by relatively few observed patient-days. Sparse history strata were retained in the analysis but were considered when interpreting estimates from later hospital days.

Model-based conditional support for the binary any-IV fluid process was also assessed using the fitted treatment model. For each patient-day, we estimated the conditional probability of IV-fluid administration given management period, hospital day, previous-day fluid volume, previous-day warning-sign status, and baseline covariates. We additionally calculated the conditional probability of the fluid state observed. The distribution of these realised-state probabilities, including the proportions <0·05 and <0·01, was examined to identify longitudinal histories with weak conditional support.

Among patient-days receiving IV fluid, conditional support for the continuous fluid amount was evaluated on the log-positive-fluid scale. Observed positive volumes were compared with their conditional predictions from the positive-fluid model, and standardised residuals were examined to identify volumes that were unusual given the participant's observed history. The distribution and upper tail of positive IV-fluid volumes were also examined by management period and hospital day.

Because observed-data diagnostics alone do not establish support for the cross-period intervention used in the interventional decomposition, we additionally evaluated support for the previous-day IV-fluid process under the hybrid management worlds entering the decomposition. For the earlier-world contrast, the previous-day IV-fluid process was generated according to the ≥2021 treatment mechanism while the outcome world and current-day management process were retained under the 2004–2008 mechanism. This diagnostic therefore corresponded directly to the intervention defining (R_01_). For each previous-day fluid state contributing to shock risk on hospital days 2–5, we assessed how well the simulated state was supported under the 2004–2008 treatment mechanism, conditional on the preceding simulated fluid history, evolving warning-sign history, hospital day, and baseline covariates.

For simulated positive previous-day IV-fluid values, we additionally calculated the standardised log-volume residual under the 2004–2008 positive-fluid model. Simulated positive volumes were compared with the observed 2004–2008 hospital-day-specific positive-fluid distribution, and we recorded whether values fell outside the observed 1st–99th percentile range or the observed minimum–maximum range. We also assessed whether the corresponding longitudinal history was represented by fewer than 5 or fewer than 10 observed patient-days under the 2004–2008 management process. These diagnostics therefore evaluated support for both the binary decision to administer IV fluid and the conditional positive-fluid amount in the specific cross-period intervention required for the earlier-world decomposition, rather than assessing positivity only marginally or at a single hospital day.

Baseline covariate support across management periods was also examined for age, sex, illness day at admission, admission haematocrit, admission tachycardia, and DENV serotype. Where a baseline covariate level lacked complete support across the management periods being contrasted, robustness was evaluated using a restricted standardisation population that excluded the unsupported level while leaving the nuisance-model structure and longitudinal simulation algorithm unchanged.

**Recursive g-computation**

For each Monte Carlo replicate, baseline characteristics were retained at their observed values and the longitudinal history was generated sequentially. On each hospital day, receipt of any IV fluid was first generated from the fitted binary treatment model. For participants assigned a positive fluid indicator, IV-fluid volume was generated from the fitted positive-volume model and an empirical residual sampled from the corresponding management period. The time-varying warning-sign process was then updated using the newly generated fluid history, followed by generation of the discrete-time shock outcome among participants who had not previously developed shock.

Once a participant developed shock, that participant was considered to have experienced the outcome for the cumulative-risk estimand and was no longer at risk of a first shock on subsequent hospital days. The daily simulation therefore reproduced the incident-risk-set structure used in the observed-data analysis. Participants contributed simulated patient-days only through the last hospital day on which they were observed in the analytic dataset. For cumulative in-hospital shock risk, the denominator remained the baseline population eligible for the incident-shock analysis. Because late hospital days contained fewer participants and showed greater uncertainty in recursive treatment calibration, we prespecified an analysis restricted through hospital day 3 as a sensitivity analysis.

The same nuisance-model architecture was used for comparisons among different management periods.

**Fluid-volume support and influence diagnostics**

Because IV-fluid volume was a continuous time-varying mediator, we evaluated the empirical support of the observed fluid distribution before fitting the final g-computation models. Diagnostics included the observed distribution of positive fluid volumes by management period and hospital day, the frequency of observations in the upper tail, and the influence of high-volume observations on the fitted nuisance models and recursive simulations. The primary nuisance-model calibration and g-computation did not truncate positive IV-fluid volumes. An alternative prespecified approach to management of the extreme upper tail was reserved for sensitivity analysis. These analyses were designed to protect the recursive simulation from implausible extrapolation or excessive influence of a small number of observations.

**Standardisation and sensitivity analyses**

The primary g-computation standardised the longitudinal counterfactual risks over the empirical distribution of baseline characteristics in the prespecified target population. DENV serotype was included in the nuisance models because both the distribution of circulating serotypes and disease severity differed across calendar periods. A sensitivity analysis excluded DENV-4 from the standardisation population to evaluate robustness to incomplete cross-period serotype support. The nuisance-model structure and longitudinal simulation algorithm were otherwise left unchanged.

The principal sensitivity analyses therefore evaluated: (1) restriction of the longitudinal analysis through hospital day 3; (2) exclusion of DENV-4 from the standardisation population; and (3) the alternative prespecified approach to management of the extreme upper tail of the IV-fluid distribution. These analyses were intended to assess robustness to follow-up length, cross-period serotype support, and fluid-volume positivity or influence, respectively.

**Supplementary Results**

**Nuisance-model selection and calibration**

Candidate nuisance models were compared using participant-level cross-validation and recursive natural-course calibration. The retained primary system comprised the parsimonious any-IV model (A1), the P1 positive-fluid mean model with management-period-specific empirical residual resampling (P1E), the parsimonious warning-sign model (L1), and the parsimonious shock-hazard model with categorical hospital day (Y1). More flexible candidates were not retained because they did not provide sufficiently consistent improvement in out-of-sample prediction or recursive natural-course reproduction to justify the additional complexity.

**Positivity and longitudinal support**

Observed support became more limited in some later hospital-day and history-specific strata. In the cross-period diagnostic corresponding to the earlier-world decomposition, the ≥2021 previous-day IV-fluid process was introduced within the 2004–2008 management world. Overall conditional support for the imposed fluid states was generally present, although support deteriorated at later hospital days. Across simulated previous-day fluid states contributing to shock risk through hospital day 5, 2·58% had a conditional realised-state probability below 0·05 and 0·61% had a probability below 0·01 under the 2004–2008 treatment mechanism. These proportions increased on hospital day 4 to 5·53% and 2·35%, respectively. Empirical history-specific support also became more limited late in follow-up: 21·0% of simulated states overall, and 49·8% on hospital day 4, occurred in longitudinal history strata represented by fewer than five observed 2004–2008 patient-days.

Support for the magnitude of positive IV-fluid administration was comparatively stronger. Among simulated positive previous-day fluid values, 2·23% had conditional residuals outside the 1st–99th percentile range of the 2004–2008 residual distribution and 0·78% fell outside its observed residual range. These findings indicated that the principal support limitation arose predominantly from the relative scarcity of some late-hospital-day fluid-treatment states and histories in 2004–2008 rather than from extreme conditional positive-fluid volumes. This pattern motivated the sensitivity analysis restricting follow-up to hospital days 2–3. Baseline covariate support was generally adequate across management periods, although DENV-4 was absent from the 2004–2008 period and present in the ≥2021 period; this motivated the separate sensitivity analysis excluding DENV-4 from the standardisation population.

**Sensitivity analysis**

Three sensitivity analyses examined whether the longitudinal interventional decomposition was sensitive to the duration of shock follow-up, the serotype composition of the standardisation population, or extreme values generated by the simulated IV-fluid process. In the primary analysis comparing 2004–2008 with ≥2021, the standardised cumulative shock risks were 8·84% and 2·12%, respectively, corresponding to a total risk difference of 6·72 percentage points (95% CI 0·90 to 15·28). The earlier-world interventional indirect effect through the previous-day IV-fluid process was 2·64 percentage points (95% CI 1·17 to 4·86), and the corresponding Shapley-averaged indirect effect was 1·89 percentage points (0·78 to 3·41). Across all three sensitivity analyses, the earlier-world indirect effect remained positive and of similar magnitude, ranging from 2·10 to 2·76 percentage points. The largest change occurred when follow-up was restricted to hospital days 2–3, whereas excluding DENV-4 from the standardisation population and capping extreme simulated IV-fluid volumes had little influence on the indirect-effect estimate (Supplementary Table 2).

**Exclusion of DENV-4 from the standardisation population**

Excluding DENV-4 from the standardisation population reduced the target population from 1,797 to 1,626 participants while leaving nuisance-model estimation otherwise unchanged. For the 2004–2008 versus ≥2021 comparison, the standardised risks increased from 8·84% to 9·14% under the 2004–2008 management world and from 2·12% to 2·25% under the ≥2021 world. The resulting total risk difference was 6·89 percentage points (95% CI 0·93 to 14·14), compared with 6·72 percentage points in the primary analysis.

The earlier-world indirect effect was 2·76 percentage points (95% CI 1·21 to 4·91), only 0·12 percentage points larger than the primary estimate of 2·64 percentage points. The corresponding earlier-world remaining effect was 4·13 percentage points (−1·27 to 10·35), and the Shapley-averaged indirect effect was 1·99 percentage points (0·78 to 3·56). Thus, exclusion of DENV-4 from the standardisation target population produced little change in either the total effect or the estimated contribution of the previous-day IV-fluid process (Supplementary Table 2).

**Capping extreme simulated IV-fluid volumes**

In the fluid-cap sensitivity analysis, generated positive daily IV-fluid volumes were capped at 106·06 mL/kg/day, approximately the 99th percentile of positive fluid volumes in the final eligible observed data. Observed fluid values and the data used to fit the nuisance models remained uncapped. For the primary ≥2021 comparison, 3·24% fluid draws reached the cap in the point analysis; these draws represented 0·88% of all generated draws and accounted for a 1·68% reduction in total simulated fluid volume. Across bootstrap replicates, a mean of 3·39% of positive draws were capped (2·5th–97·5th percentile, 1·90–5·22), corresponding to a mean reduction of 1·83% in simulated fluid volume (0·91–3·02). Within trajectories using the ≥2021 fluid process, cap activation was concentrated early in hospitalisation, affecting a mean of 4·21%, 4·92%, and 3·62% of positive draws on days 1, 2, and 3, respectively, compared with 1·35% on day 4 and 0·41% on day 5.

After capping, the standardised risks were 8·77% under the 2004–2008 management world and 1·70% under the ≥2021 world, yielding a total risk difference of 7·07 percentage points (95% CI 1·76 to 15·58). The earlier-world indirect effect was 2·65 percentage points (1·17 to 4·86), essentially unchanged from the primary estimate of 2·64 percentage points (1·17 to 4·86). The earlier-world remaining effect was 4·42 percentage points (−0·13 to 11·40), and the Shapley-averaged indirect effect was 1·81 percentage points (0·75 to 3·29). Thus, although a small proportion of simulated positive fluid values occupied the extreme upper tail, capping these values had negligible influence on the earlier-world indirect effect, indicating that the primary decomposition was not driven by extreme simulated IV-fluid volumes.

**Shorter follow-up through hospital day 3**

Restricting cumulative shock follow-up to hospital days 2–3 reduced the standardised risks under both management-period worlds. For the 2004–2008 versus ≥2021 comparison, the risks were 5·53% and 0·78%, respectively, compared with 8·84% and 2·12% through hospital day 5. The corresponding total risk difference was 4·75 percentage points (95% CI 0·64 to 10·78), 1·98 percentage points smaller than the day-5 estimate of 6·72 percentage points.

The earlier-world indirect effect was 2·10 percentage points (95% CI 0·70 to 4·13), compared with 2·64 percentage points (1·17 to 4·86) in the primary analysis, an absolute reduction of 0·54 percentage points. The earlier-world remaining effect was 2·65 percentage points (−0·80 to 7·27), and the Shapley-averaged indirect effect was 1·34 percentage points (0·45 to 2·70). Thus, shortening follow-up attenuated both the total cumulative shock contrast and the indirect effect, but the indirect-effect estimate remained positive and its confidence interval excluded zero.

Overall, the sensitivity analyses supported the robustness of the primary interventional decomposition (Supplementary Table 2). Excluding DENV-4 from the standardisation population and capping extreme simulated IV-fluid volumes produced minimal changes in the earlier-world indirect effect. Restricting follow-up through hospital day 3 produced a smaller indirect-effect estimate, in parallel with a smaller total cumulative shock contrast, but did not alter the direction of the finding. Across the four specifications, the earlier-world indirect effect ranged from 2·10 to 2·76 percentage points, with all corresponding 95% bootstrap confidence intervals excluding zero. The data are therefore consistent with changes in the previous-day IV-fluid process accounting for part of the reduction in shock risk across management periods.

**Supplementary Tables**

**Supplementary Table 1.** Evolution of paediatric dengue care practices across sequential management periods, 2004–2025.

| **Operational domain**^1^ | **2004–2008** | **2009–2015** | **2016–2020** | **≥2021** |
| --- | --- | --- | --- | --- |
| Classification framework | WHO 1997 DF/DHF/DSS | WHO 2009 DWoWS/DWWS/SD | WHO 2009 with local adaptations | WHO 2009 with local adaptations |
| Initial triage focus | DHF/DSS recognition | Warning signs and SD risk | Warning signs plus Fever Care Unit observation | Warning signs plus early safety monitoring |
| Site of observation | Primary care/hospital referral | Hospital-based structured care | Fever Care Units plus HIMJR transfer | Fever Care Units/HIMJR with refined protocols |
| IV initiation threshold | DHF/DSS or haemodynamic compromise | Warning signs or evolving plasma leakage | Earlier warning-sign based initiation | Same early initiation threshold |
| Initial fluid intensity | Lower/rescue-oriented | Structured step-down | Higher initial volumes | Lower initial volumes |
| Escalation strategy | Escalation after deterioration | Based on clinical response | More intensive resuscitation | Slower escalation |
| De-escalation strategy | Clinical improvement | Step-down by response | Longer IV therapy | Earlier de-escalation when stable |
| Monitoring | Clinical/lab reassessment | Warning signs, haematocrit, platelets, haemodynamics | Repeated clinical/lab reassessment, short-term observation | Frequent reassessment plus fluid-overload surveillance |
| Safety focus | Avoid shock | Prevent progression | Prevent progression with intensive fluids | Balance shock prevention and fluid-overload prevention |

^1^Summary of the major clinical and operational changes in dengue classification, triage, observation, intravenous fluid initiation, escalation, de-escalation, monitoring, and safety priorities across four dengue management periods in Nicaragua. The table reflects the transition from WHO 1997 DHF/DSS-based recognition toward WHO 2009 warning-sign-based triage, structured observation through Fever Care Units, and more recent conservative fluid-management refinements aimed at balancing prevention of shock with prevention of fluid overload.

DF=dengue fever; DHF=dengue haemorrhagic fever; DSS=dengue shock syndrome; DWoWS=dengue without warning signs; DWWS=dengue with warning signs; SD=severe dengue; HIMJR=Hospital Infantil Manuel de Jesús Rivera; IV=intravenous.

**Supplementary Table 2.** Sensitivity analyses of the earlier-world interventional decomposition for the 2004-2008 versus >=2021 comparison.

| **Analysis** | **Outcome horizon** | **Standardisation population** | **Simulated-fluid specification** | **Total effect, pp**  **(95% CI)** | **Earlier-world indirect effect, pp (95% CI)** ^1^ | **Earlier-world remaining effect, pp (95% CI)** | **Shapley indirect effect, pp (95% CI)** | **Shapley remaining effect, pp (95% CI)** |
| --- | --- | --- | --- | --- | --- | --- | --- | --- |
| Primary analysis | Days 2-5 | Pooled eligible four-era population, n=1,797 | Stochastic, uncapped | 6.72 (0.90 to 15.28) | 2.64 (1.17 to 4.86) | 4.09 (-1.07 to 11.01) | 1.89 (0.78 to 3.41) | 4.83 (-1.47 to 12.66) |
| Short follow-up^2^ | Days 2-3 | Exact primary pooled population, n=1,797 | Stochastic, uncapped | 4.75 (0.64 to 10.78) | 2.10 (0.70 to 4.13) | 2.65 (-0.80 to 7.27) | 1.34 (0.45 to 2.70) | 3.41 (-1.14 to 8.76) |
| DENV4-excluded standardisation^3^ | Days 2-5 | Primary pooled population excluding DENV4 from standardisation, n=1,626 | Stochastic, uncapped | 6.89 (0.93 to 14.14) | 2.76 (1.21 to 4.91) | 4.13 (-1.27 to 10.35) | 1.99 (0.78 to 3.56) | 4.90 (-1.72 to 11.79) |
| Capped simulated fluids^4^ | Days 2-5 | Pooled eligible four-era population, n=1,797 | Stochastic; positive simulated volumes capped at 106.06 mL/kg/day | 7.07 (1.76 to 15.58) | 2.65 (1.17 to 4.86) | 4.42 (-0.13 to 11.40) | 1.81 (0.75 to 3.29) | 5.26 (-0.35 to 13.16) |

^1^Earlier-world indirect effect=R_00_-R_01_. CIs are two-sided 95% percentile intervals from B=1,000 participant bootstraps.

^2^Short follow-up restricts cumulative shock to days 2-3.

^3^DENV4 was excluded only from standardisation; nuisance-model fitting retained DENV4.

^4^The 106.06 mL/kg/day cap applied only to simulated positive IV-fluid volumes; observed values and nuisance-model fitting remained uncapped.

pp=percentage points; IV=intravenous.

**Supplementary Figure 1. Paediatric dengue fluid-management protocols across four clinical management periods in Nicaragua.**

Columns show 2004–2008 (WHO 1997 classification), 2009–2015 (WHO 2009 adoption), 2016–2020 (Febrile care unit adoption [Unidad de atención a febriles]), and ≥2021 (further local refinements; observation ended in January 2025). Rows compare non-shock or warning-sign management (A), compensated shock (B), and hypotensive shock (C). Historical dengue haemorrhagic fever (DHF) grades are retained for comparison. Filled boxes indicate initial management decisions, outlined boxes subsequent steps, and dashed branches selected historical rescue responses. Downward arrows indicate step-down treatment conditional on improvement and reassessment. Infusion rates are expressed in mL/kg/h; boluses are total volumes in mL/kg administered over the stated interval. Maintenance denotes ongoing support when oral intake remains inadequate after stabilisation. For the study, compensated shock was defined as capillary refill >2 s with tachycardia, tachypnoea, weak pulse, or cold extremities. Hypotensive shock was defined as hypotension for age or pulse pressure ≤20 mmHg with at least one sign of circulatory compromise, including weak or undetectable pulse, tachycardia, cold extremities, or capillary refill >2 s. Assessment included perfusion, haemodynamics, urine output, fluid balance, and haematocrit trends. Rescue fluids were also administered for persistent instability with elevated haematocrit, and urgent assessment and transfusion was provided for bleeding; and when haematocrit fell without haemodynamic recovery. During ≥2021 IV support was reduced as plasma leakage resolved and oral intake recovered, with surveillance for overload during reabsorption, typically after 24–48 h of vascular leakage onset. DF=dengue fever; DHF=dengue haemorrhagic fever; DSS=dengue shock syndrome; Hct=haematocrit; IV=intravenous; WHO=World Health Organization.
